# Offline, explainable chest radiograph decision support for resource-limited clinics: development and benchmark evaluation of ŞYPA

**DOI:** 10.64898/2026.12.14.26370489

**Authors:** Dovran Suvhanov, Guvanch Shahanov, H.-Christian Brauweiler, Tom Schaal

## Abstract

Chest radiography is widely available, yet many resource-limited clinics lack on-site radiologists, reliable internet connectivity, and specialized computing infrastructure. We developed ŞYPA, an offline, explainable artificial intelligence (AI) decision-support system with a Turkmen, Russian, and English interface, designed as a cognitive aid rather than an autonomous diagnostic device. In this retrospective benchmark evaluation, ŞYPA v1 combined a pediatric pneumonia classifier (EfficientNet-B0, trained on 5,216 radiographs of children aged 1–5 years), a 14-label classifier (EfficientNet-B0, trained on a 30,000-image CheXpert subset), and a publicly available TorchXRayVision DenseNet-121 model, complemented by saliency maps, anatomical segmentation, and automated cardiothoracic ratio measurement. Classification performance was evaluated on the Kermany pediatric test set (n = 624) and the CheXpert validation set (n = 202 frontal radiographs, three-radiologist consensus). For pediatric pneumonia, the ensemble achieved an area under the receiver operating characteristic curve (AUROC) of 0.95 (95% confidence interval [CI] 0.94–0.97), compared with 0.97 for the pediatric model and 0.65 for the predominantly adult-trained public model. At the default threshold of 0.5, ensemble sensitivity was 2%, with 100% specificity. On the CheXpert validation set, AUROC ranged from 0.82 (95% CI 0.76–0.87) for enlarged cardiomediastinum to 0.93 (95% CI 0.88–0.96) for a normal study among findings with at least 10 positive cases. Reuse of benchmark data for checkpoint selection and threshold derivation limited the independence of performance estimates. Classification required 51–53 ms per radiograph on a consumer laptop with partial graphics acceleration, excluding visualization and segmentation. These findings demonstrate the technical feasibility of offline classification while highlighting clinically important threshold-related failures and potential age-related domain shift. Independent external validation, probability recalibration, evaluation of a planned deferral mechanism, and prospective local assessment are required before routine clinical use.

**Author Summary:** Many healthcare facilities have access to chest X-rays but lack radiologists, reliable internet connections, or advanced computing equipment. We developed ŞYPA, a computer-based tool designed to help healthcare professionals interpret chest X-rays without requiring an internet connection. It provides visual explanations of its predictions and is available in Turkmen, Russian, and English.

We evaluated ŞYPA using existing chest X-ray collections from children and an adult population. Although the system generally distinguished normal images from those showing abnormalities, we identified important weaknesses. A model trained predominantly on adults performed considerably worse when assessing pneumonia in young children than a model trained specifically on children. Moreover, at its default decision threshold, the combined system detected only 2% of pediatric pneumonia cases, despite its otherwise promising ability to distinguish between images.

Our findings illustrate why good performance on research datasets does not necessarily translate into safe clinical decisions. Offline artificial intelligence could help address technological and language barriers in underserved healthcare settings, but its predictions must be evaluated carefully in the populations where it will be used. Before ŞYPA can support routine clinical care, further independent testing, locally adapted decision thresholds, and evaluation of clinician oversight are necessary.

## Introduction

Lower respiratory infections, defined by the Global Burden of Disease study as pneumonia or bronchiolitis, remain a leading infectious cause of death. In 2021 they caused an estimated 502,000 deaths among children younger than 5 years, about half of them in countries with a low Socio-demographic Index [1]. Chest radiography is the first-line imaging test for suspected pneumonia and for signs of heart disease such as cardiomegaly. It is also central to tuberculosis screening, where the World Health Organization (WHO) allows computer-aided detection to replace human readers of digital chest radiographs in people aged 15 years and older [2].

Imaging equipment, and the specialists who interpret the images, are distributed unequally: low- and middle-income countries face major shortages of both [3, 4]. Several countries of Eastern Europe and Central Asia have run periodic population fluorography programs for decades [5], and agreement between clinicians reading chest radiographs can be limited [6]. A clinician in a district clinic may therefore face a radiograph with no radiologist to ask.

Deep learning models trained on large public datasets have reported radiologist-level performance on retrospective benchmarks [7, 8], and open model libraries now make pretrained chest radiograph classifiers freely available [9]. The distance between such benchmarks and clinical benefit has been called the "AI chasm" [10, 11]. Models lose accuracy on data from other hospitals [12], and most published external validations of radiology deep learning report lower performance than in development data [13]. Models can also learn shortcuts unrelated to disease [14], under-diagnose under-served patient groups [15], and produce saliency maps that localize pathology worse than radiologists do [16]. Real-world utility, rather than benchmark accuracy, is the standard against which such tools should now be judged [17].

Trustworthiness is increasingly seen as a property of the socio-technical system in which a model is embedded, not of the model alone. It depends on clear human–AI roles, visible failure modes and longitudinal performance monitoring [18]. Resource-limited clinics add constraints that benchmark studies rarely address. Many AI systems assume continuous internet access or graphics processing units (GPUs). Most training data come from adults in high-income countries, while children need dedicated evidence and readiness frameworks [19]. Digital competence and AI readiness of the health workforce vary widely [20, 21], and decision support that is poorly designed invites automation bias, in which clinicians accept erroneous advice [22]. International guidance therefore requires transparency, human oversight, fairness and robustness across the whole AI lifecycle [23, 24].

We developed ŞYPA (Turkmen for "healing") at the Institute of Telecommunications and Informatics of Turkmenistan to address these constraints. ŞYPA runs on standard laptops without internet, keeps all images and records on the local machine, and offers a Turkmen, Russian and English interface. The application presents a saliency map for the highest-ranked finding, an anatomical overlay, and an automatically measured cardiothoracic ratio. The system is intended as a cognitive aid and triage tool for clinicians, never as an autonomous reader. Explainable decision support has recently been validated prospectively in Central Asian cardiology [25]; to our knowledge, no offline chest radiograph decision-support system with a Turkmen-language interface has been described.

The objective of this study was to develop ŞYPA as an offline chest radiograph decision-support prototype and to characterize its classification performance, technical feasibility, and limitations using existing benchmark datasets. Particular attention was given to discrimination and threshold-dependent performance, potential age-related domain shift, and requirements for responsible deployment in resource-limited healthcare settings. The study does not establish clinical effectiveness or readiness for routine deployment. We addressed three research questions:

- **RQ1.** What discriminatory performance do the individual ŞYPA classifiers and their ensemble achieve on the selected pediatric and CheXpert benchmark datasets?
- **RQ2.** How does threshold selection affect classification performance, what differences are observed between models developed for different patient populations, and what classification runtimes are achievable on a consumer laptop?
- **RQ3.** What methodological, technical, and organizational limitations must be addressed before ŞYPA can be evaluated as a clinical decision-support system in resource-limited healthcare settings?

## Materials and methods

### Ethics Statement

This retrospective study involved secondary analysis of previously published, de-identified chest radiographs from the Kermany and CheXpert datasets. No participants were recruited or contacted, and no locally collected patient data were used. The datasets were analyzed in accordance with their respective data use conditions. No additional ethics committee approval or individual informed consent was sought for this secondary analysis. The original datasets were collected and de-identified by their respective providers under their own ethical procedures. Future research involving locally collected patient data will commence only after the necessary ethical approvals have been obtained.

### Study design and reporting standards

This study comprises the development and retrospective benchmark evaluation of a chest radiograph decision-support prototype using previously published, de-identified datasets. Stage A, completed on 5 October 2026, evaluated ŞYPA v1 on the Kermany pediatric test set and the CheXpert validation split. Because the CheXpert validation split contributed to checkpoint selection and threshold derivation, and the Kermany test set was used to derive the pneumonia decision threshold, this evaluation does not constitute a fully independent validation of the finalized system. Threshold-dependent results obtained using thresholds derived from the corresponding evaluation datasets are interpreted as apparent performance estimates. A subsequent Stage B study is planned to compare v1 and a proposed v2 pipeline incorporating age-based model routing, probability recalibration, and a deferral mechanism, using external adult and pediatric datasets with radiologist reference standards. Stage B will be reported separately. Prospective local validation (Phase 2) is outside the scope of this study.

Reporting was informed by TRIPOD+AI [26], the 2024 update of the Checklist for Artificial Intelligence in Medical Imaging (CLAIM) [27], and STARD-AI [28]. Stage A used the software at commit e67ee39 (5 October 2026; classification, saliency maps, validation and thresholds); DICOM handling was added in commit 8045378 (5 October 2026), and the similar-case library was added on 6 October 2026 (commit c49dda2).

### Datasets, cohort selection and data splitting

Table 1 lists every dataset and the role it plays. The pediatric pneumonia classifier was trained on the Guangzhou pediatric chest radiograph collection of Kermany et al. [29], which contains anteroposterior radiographs of children aged 1–5 years. The 14-label classifier was trained on a 30,000-image subset of CheXpert-v1.0-small [8]. The third model, TorchXRayVision DenseNet-121, was used with its published weights [9].

**Table 1.** Datasets, populations and roles in this study.

| Dataset | Population and origin | Images used | Role in this study | Reference standard | Access |
|---|---|---|---|---|---|
| Kermany pediatric pneumonia [29] | Children aged 1–5 years; Guangzhou, China | Train 5,216 (1,341 normal / 3,875 pneumonia); validation 16 (8 / 8); test 624 (234 / 390) | v1 pneumonia model: training, checkpoint selection (16 images), test, pneumonia threshold derivation | Physician grading of radiographs [29] | CC BY 4.0 (Mendeley Data) |
| CheXpert-v1.0-small, training subset [8] | Almost all adults; Stanford Hospital, USA | 30,000 (subset of the training split; the System architecture, calibration and explainability section) | v1 14-label model: training | Labels extracted from radiology reports, including uncertain labels [8] | Stanford research use agreement |
| CheXpert validation split [8] | Adult cohort; Stanford Hospital, USA | 202 frontal radiographs | v1 14-label model: checkpoint selection; derivation of 8 thresholds; benchmark evaluation | Consensus of three board-certified radiologists [8] | Stanford research use agreement |
| TorchXRayVision densenet121-res224-all [9] | NIH ChestX-ray14, PadChest, CheXpert, MIMIC-CXR, OpenI, Google-relabeled NIH and RSNA data, mostly adults [9] | Not retrained | v1 general model (18 outputs) | Published weights [9] | Open source |
| VinDr-CXR test split [30] | Adults; two hospitals in Hanoi, Vietnam; posteroanterior views | 3,000 (2,052 normal / 948 abnormal) | Planned external test (Stage B), adults | Consensus of five radiologists [30] | PhysioNet credentialed [32] |
| VinDr-PCXR test split [31] | Children younger than 10 years; a pediatric hospital, Vietnam; posteroanterior views | 1,397 | Planned external test (Stage B), children | Radiologist annotation; no consensus or second reading is described for the test split [31] | PhysioNet restricted [32] |
| RSNA Pneumonia Detection Challenge [33] | Adults; subset of NIH ChestX-ray14 [34] | 26,684 | Not used here; reserved for retraining (the Future research directions section) | Radiologist annotation of pneumonia opacities [33] | Public competition data |

Stage B will use the test splits of VinDr-CXR [30], an adult dataset from two Vietnamese hospitals, and VinDr-PCXR [31], a pediatric dataset from a Vietnamese children’s hospital; both are distributed through PhysioNet [32], VinDr-CXR under credentialed access and VinDr-PCXR under restricted access. No VinDr radiograph was analyzed for this report. A random sample of 2,000 radiographs from the training split of each dataset will serve only to fit the v2 safety layer. The RSNA Pneumonia Detection Challenge data [33] were not used in this study and are reserved for retraining (the Future research directions section): they derive from NIH ChestX-ray14 [34], which is also part of the TorchXRayVision training data [9], so they could not serve as an independent test set.

Only frontal radiographs were included; lateral views were excluded. Each dataset was used with the split distributed by its publisher; no identical image and no file-name identifier (pneumonia: person number plus pneumonia type; normal: image series plus number) occurred in both the Kermany training and test splits, but the dataset has no patient list to confirm this (the Limitations section). In Stage B, v2 will retrain no model: its recalibration parameters, conformal quantiles and thresholds will be fitted on the 2,000-radiograph samples, and no external test image will be used for fitting. ŞYPA findings are mapped to the VinDr-CXR and VinDr-PCXR labels by a pre-specified table (S1 Table), and Stage B analyses will be stratified by age group (adult versus pediatric datasets and, in VinDr-PCXR, under 1 year, 1–5 years and 6 years or older) and, where metadata permit, by sex and projection. S2 Table describes both external test sets.

Three further overlaps limit the independence of the v1 benchmark sets. The per-label validation AUROCs stored with the 14-label model are identical to that model’s AUROCs on the CheXpert validation split, which shows that this split was used to select the training checkpoint. The TorchXRayVision model was also trained on CheXpert data [9], so for two of the three models the CheXpert validation split comes from the same institution as part of the training data. Exact image-level and patient-level independence from Model C’s training data has not been established. Finally, the similar-case library contains 826 radiographs (624 from the Kermany test set and 202 from the CheXpert validation set), and the teaching cases are drawn from these sets: the first 15 images per class from the Kermany test set and up to 50 from the CheXpert validation set (the System architecture, calibration and explainability section).

### Image preprocessing and standardization

The application accepts PNG, JPEG, and, following the Stage A evaluation commit, DICOM files. DICOM images are converted with the stored rescale slope and intercept and the window or VOI look-up table, and MONOCHROME1 images are inverted; an automated test checks the inversion. Images are converted to 8-bit grayscale, scaled to the range 0–1 and resized to 224 × 224 pixels by bilinear interpolation, without preserving the aspect ratio. The two EfficientNet models receive the grayscale image replicated to three channels and normalized with ImageNet statistics; the TorchXRayVision model receives intensities rescaled to the range −1,024 to 1,024, as its authors specify [9]. The segmentation model receives a 512 × 512 image. A rule-based check on a 128 × 128 copy of the image warns when an upload is unlikely to be a chest radiograph: when the mean color saturation exceeds 0.06 or more than 8% of pixels are strongly colored, when more than 35% of pixels are near-white, or when the standard deviation of gray levels is below 15.

Three properties of v1 preprocessing will change only when the models are retrained (the Future research directions section), because changing them at inference would no longer match the conditions under which the models were trained. First, resizing without preserving the aspect ratio distorts thoracic geometry and may affect segmentation quality and the mask-derived cardiothoracic ratio; retrained models will receive images padded to a square. Second, deterministic preprocessing during training and inference must be consistent, verified by comparison of PyTorch and ONNX outputs on the same images; training-only augmentation (including flipping and ±10° rotation) is distinct from deterministic preprocessing. Third, v1 training applied horizontal flipping, which can mirror cardiac situs; retraining will exclude it.

### System architecture, calibration and explainability

Fig 1 shows the pipeline and the clinician’s place in it. All models run locally through ONNX Runtime or PyTorch; no step requires internet access.

**Fig 1.**
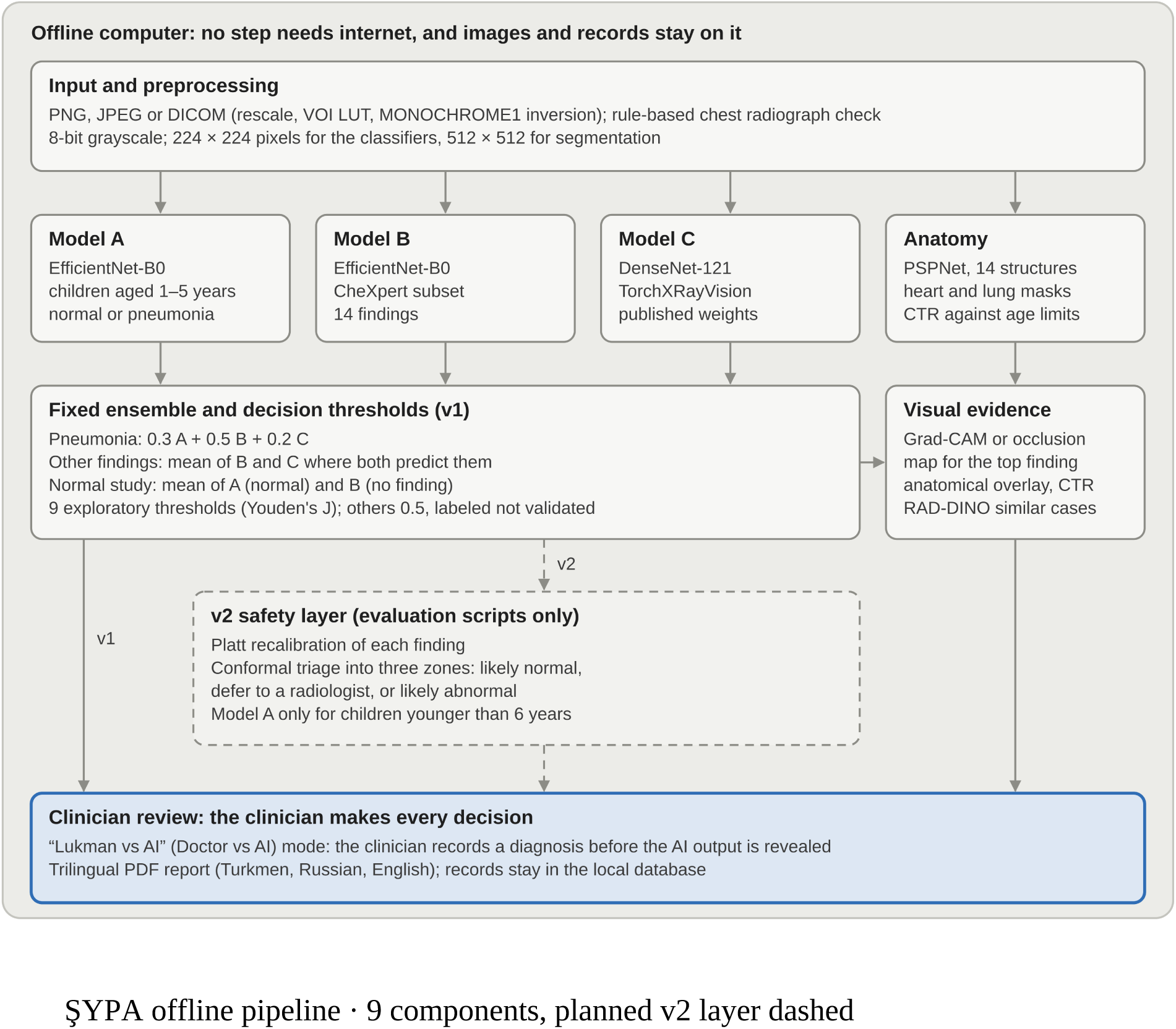
Architecture of the ŞYPA offline chest radiograph decision-support system. Three classifiers contribute to a fixed ensemble, supplemented by anatomical segmentation and visualizations intended to support clinician review. The diagram includes application components added after the Stage A evaluation. Dashed components indicate the proposed v2 safety layer implemented in the evaluation scripts but not yet integrated into the application.

#### Classifiers (v1)

Model A is an EfficientNet-B0 [35] initialized with ImageNet weights (4,010,110 parameters) with two outputs, normal and pneumonia. It was trained for 10 epochs with a batch size of 32 and unweighted cross-entropy on the CPU of a Windows PC (Intel Core i5-7500). Training used the AdamW optimizer (learning rate 10⁻⁴, weight decay 10⁻²) with random horizontal flipping and ±10° rotation as data augmentation; images were converted to grayscale, resized to 224 × 224 pixels, replicated to three channels and normalized with ImageNet statistics. The checkpoint with the best accuracy on the 16-image validation folder was exported to ONNX. According to the developers’ records, model A was trained three times (31 May, 1 June and 24 June 2026) because files were lost and development moved to another computer. The first two runs used a class-weighted loss, the last did not; accuracy on the Kermany test set was 86.2%, 85.4% and 85.4%. The last run, not the most accurate one, was evaluated. Two further training scripts in the code archive belong to other experiments, one of them an attempt at higher accuracy; neither produced the evaluated weights. Model B is an EfficientNet-B0 with 14 sigmoid outputs, trained for 5 epochs with binary cross-entropy on a 30,000-image subset of the CheXpert training split at 224 × 224 pixels; its checkpoint was selected by mean AUROC on the CheXpert validation split (0.773). Only frontal views were used, uncertain labels were mapped to positive (U-Ones strategy), and missing labels were mapped to negative. The 30,000-image random subset was drawn with seed 42 from 191,027 frontal training images; its size was set by computing time, not by a sample size calculation. Training used the AdamW optimizer (learning rate 5 × 10⁻⁵, weight decay 10⁻⁴) with cosine-annealing schedule, random horizontal flipping and ±10° rotation as data augmentation, three-channel grayscale input and ImageNet normalization. Model C is the TorchXRayVision DenseNet-121 [36] with 18 outputs, used without retraining [9]. EfficientNet-B0 was chosen because it is small enough to be trained on the available computers and run offline without a graphics card; it was not formally compared with other networks, and its settings were not tuned systematically.

#### Ensemble and thresholds (v1)

The ensemble rule was fixed before evaluation, not learned. For pneumonia, the score is the mean of model B and a weighted score of 0.6 × model A + 0.4 × model C, giving effective weights of 0.3, 0.5 and 0.2 for models A, B and C. For other findings predicted by both models B and C the score is their mean; otherwise the single available score is used. The normal-study score is the mean of model A’s normal output and model B’s no-finding output. The output covers 19 findings, including a normal study. The component model outputs are combined as classification scores; their numerical comparability and probabilistic interpretation were not established in Stage A. For nine findings, an exploratory decision threshold was derived by maximizing Youden’s J [37], applied only where the model was informative (AUROC ≥ 0.6) and the number of positive cases was at least ten: eight on the CheXpert validation split and pneumonia on the Kermany test set. The remaining findings use 0.5 and are labeled as not validated in the interface. A check found that no single model improved the CheXpert validation AUROC of any finding with at least 10 positive cases by 0.02 or more over the ensemble, so the rule was kept.

#### Anatomy and cardiothoracic ratio

The TorchXRayVision PSPNet [38], trained on the ChestX-Det annotations [39], segments 14 anatomical structures, including both lungs and the heart. The cardiothoracic ratio (CTR) is computed from the masks as the horizontal width of the heart mask divided by the horizontal distance between the outer edges of the two lung masks, which approximates the internal thoracic diameter. It is interpreted against age-specific upper limits of 0.65 under 1 year, 0.60 at 1–2 years, 0.52 at 2–7 years and 0.50 from 7 years and in adults, which approximate the upper ends of the normal ranges of the cardiothoracic index in healthy children [40, 41]; the interface adds a note that anteroposterior projections magnify the heart. An earlier build used the ianpan/chest-x-ray-basic model for lung and heart segmentation; it is not part of the evaluated version.

#### Explainability and similar cases

For the highest-ranked finding, ŞYPA shows a Grad-CAM map [42] computed on the last dense block of model C (features.denseblock4). When Grad-CAM is unavailable it falls back to occlusion sensitivity [43] on the ONNX models: each cell of an 8 × 8 grid is replaced in turn by a constant value, and the drop in the score of the top class is recorded. In the application version extended after Stage A, RAD-DINO image embeddings [44] retrieve the most similar labeled radiographs from the 826-image library by nearest-neighbor search.

#### Human in the loop

In the "Lukman vs AI" (Doctor vs AI) mode, a clinician records a structured diagnosis before the AI output is revealed. Agreement is logged on the local machine and summarized with Wilson 95% confidence intervals [45]. The same mode offers labeled teaching cases drawn from the benchmark sets: the first 15 radiographs of each class in the Kermany test set and up to 50 from the CheXpert validation split. A trilingual PDF report lists the findings with their classification scores and the saliency map. The clinician writes the conclusion, freely or from editable templates; an optional draft narrative is assembled from the findings and measurements by fixed rules, without a generative language model.

#### Safety layer (v2, planned for Stage B)

v2 retains the three v1 models and their weights, but modifies the contribution of the models through age-based routing and adds post-hoc recalibration and triage, which are implemented in the evaluation scripts but not yet in the application (Fig 1). First, age routing: model A contributes only for children younger than 6 years, a rule intended to reflect the upper end of its training population; when age is unknown, it is used only for radiographs from pediatric sources, and without it the pneumonia score is the mean of models B and C. Second, recalibration: each finding’s score is recalibrated by two-parameter logistic (Platt) scaling [46], which, unlike temperature scaling, can also move the decision boundary. Third, triage: class-conditional (Mondrian) split conformal prediction [47] with α = 0.05, applied to the recalibrated probability that a radiograph is abnormal (not a normal study), assigns each radiograph to likely normal, defer to a radiologist (the prediction set contains both labels or neither) or likely abnormal; the intended target is at most 5% of abnormal radiographs labeled likely normal, conditional on the assumptions of a valid class-conditional conformal procedure. All v2 parameters, and v2 thresholds that maximize Youden’s J, will be fitted on the 2,000-radiograph sample from the training split of each external dataset, which mimics local recalibration before deployment. Recalibration and conformal quantiles are thus fitted on the same sample. Because the Platt slope is constrained to be positive, recalibration is a strictly increasing transformation, and because each conformal quantile is an order statistic of the recalibration scores, the triage retains the coverage guarantee of split conformal prediction applied to the uncalibrated v2 scores, which contain no parameter fitted on the recalibration sample. This guarantee assumes exchangeability between recalibration and test radiographs, which holds only approximately because their reference standards differ (S2 Table).

#### Software

ŞYPA runs on Python 3.14 with PyTorch 2.14, ONNX Runtime 1.30, TorchXRayVision 1.5.4, Streamlit 1.64, scikit-learn 1.9.1, pydicom 3.0.2 and ReportLab 5.0.1; model A was trained with Python 3.13 on a Windows PC and model B with Python 3.11 on Apple silicon. Stage A metrics were computed by the validation script of the application; the Stage B evaluation scripts use NumPy, SciPy and pandas (Code availability).

### Evaluation metrics and statistical analysis

The primary metric is the area under the receiver operating characteristic curve (AUROC) for each finding. In Stage A, confidence intervals (CI) come from 1,000 bootstrap resamples (seed = 0) in the validation script, and sensitivity and specificity are reported at the default threshold of 0.5 and at the derived thresholds, with Wilson 95% CIs for proportions [45]. Stage B will use DeLong’s method [48] for AUROC CIs, with 2,000 stratified bootstrap resamples [49] as a sensitivity check, and will add the area under the precision–recall curve, positive and negative predictive values, the F1 score, sensitivity at 90% specificity and specificity at 90% sensitivity. In Stage B, v1 will use the thresholds stored after Stage A and v2 the thresholds fitted on the recalibration samples; both are fixed before the test sets are accessed.

In Stage B, v1 and v2 will be compared on the same external images: AUROCs with DeLong’s test [48], and paired sensitivity and specificity at their pre-specified thresholds with the exact McNemar test [50], two-sided, α = 0.05, with Holm correction across findings. Calibration will be summarized by the expected calibration error with 10 equal-width bins [51], the Brier score [52] and reliability diagrams, before and after recalibration. For the three-zone triage, the analysis will report coverage (the share of radiographs not deferred), sensitivity and specificity among non-deferred radiographs, the share of abnormal radiographs labeled likely normal, and the share of normal radiographs ruled out by a threshold that keeps sensitivity for abnormal radiographs at or above 95% on the recalibration sample.

In Stage B, segmentation will be evaluated on the 247 posteroanterior radiographs of the JSRT database [53], whose lungs and heart were outlined manually in the SCR database [54]: the Dice coefficient will be computed for the lungs and the heart, and the CTR, computed with ŞYPA’s definition from the predicted and from the manual masks, will be compared by mean absolute error, bias and 95% limits of agreement. Agreement between clinicians and ŞYPA in the Phase 2 reader study will be measured with Cohen’s κ [55]. Results for findings with fewer than 10 positive cases are reported but marked as unreliable. In Stage A, processing time was recorded by the validation run (the Offline runtime section).

### Data governance

The datasets analyzed in this study were obtained under the Stanford research use agreement for CheXpert and the published terms of the Kermany collection. In Stage B, VinDr-CXR and VinDr-PCXR will be used under the PhysioNet Credentialed and Restricted Health Data Use Agreements 1.5.0, respectively, and the JSRT and SCR collections under their published terms.

ŞYPA follows privacy by design. Images and records never leave the computer on which they are analyzed, and no internet connection is required. Before Phase 2, the local patient database will receive encryption at rest, role-based access and an audit log. ŞYPA is a research prototype intended to support qualified clinicians; it is not registered as a medical device in Turkmenistan or elsewhere.

## Results

### Dataset and cohort characteristics

Stage A included 826 benchmark radiographs: 624 pediatric radiographs from the Kermany test set, 390 (62.5%) with pneumonia, and 202 frontal radiographs from an adult cohort from the CheXpert validation split. In the CheXpert validation split, positive cases per finding ranged from 117 for lung opacity to none for fracture; eight findings had at least 10 positive cases (Table 2). The Kermany data give no age or sex for individual radiographs beyond the cohort range of 1–5 years [29]. The 202 CheXpert radiographs came from 200 patients; 169 were anteroposterior and 33 posteroanterior projections (age range 18–90 years; 106 male, 94 female).

**Table 2.** Stage A benchmark performance of the ŞYPA v1 ensemble. Thresholds were derived on the same sets, so sensitivity and specificity at those thresholds are apparent estimates and may be optimistic.

| Finding | Benchmark set | Positives / n | AUROC (95% CI) | Sensitivity / specificity at 0.5 | Derived threshold | Sensitivity / specificity at derived threshold |
|---|---|---|---|---|---|---|
| Pneumonia | Kermany pediatric test | 390 / 624 | 0.95 (0.94–0.97) | 2% / 100% | 0.31 | 96% / 85% |
| Normal study | CheXpert validation | 26 / 202 | 0.93 (0.88–0.96) | 54% / 95% | 0.245 | 88% / 85% |
| Edema | CheXpert validation | 42 / 202 | 0.92 (0.87–0.96) | 88% / 84% | 0.546 | 86% / 89% |
| Pleural effusion | CheXpert validation | 64 / 202 | 0.90 (0.86–0.94) | 88% / 75% | 0.504 | 88% / 76% |
| Consolidation | CheXpert validation | 32 / 202 | 0.90 (0.85–0.94) | 78% / 84% | 0.444 | 94% / 77% |
| Lung opacity | CheXpert validation | 117 / 202 | 0.89 (0.84–0.93) | 89% / 72% | 0.581 | 81% / 82% |
| Cardiomegaly | CheXpert validation | 66 / 202 | 0.84 (0.78–0.89) | 38% / 93% | 0.389 | 73% / 82% |
| Atelectasis | CheXpert validation | 75 / 202 | 0.84 (0.78–0.89) | 87% / 65% | 0.559 | 80% / 76% |
| Enlarged cardiomediastinum | CheXpert validation | 105 / 202 | 0.82 (0.76–0.87) | 4% / 100% | 0.343 | 67% / 86% |
| Pneumonia (fewer than 10 positives) | CheXpert validation | 8 / 202 | 0.77 (0.61–0.91) | 38% / 87% | — | — |
| Pneumothorax (fewer than 10 positives) | CheXpert validation | 7 / 202 | 0.75 (0.54–0.93) | 0% / 97% | — | — |

### Diagnostic classification performance

On the Kermany pediatric test set, the v1 ensemble separated pneumonia from normal radiographs with an AUROC of 0.95 (95% CI 0.94–0.97) (Table 2). The pediatric model alone reached an AUROC of 0.97, the CheXpert-trained model 0.84 and TorchXRayVision 0.65 (Table 3). The pediatric model classified 533 of 624 test radiographs correctly (85.4%; Wilson 95% CI 82.4–88.0%).

**Table 3.** AUROC of each v1 ensemble member on the Stage A benchmark sets. Model B’s checkpoint was selected on the CheXpert validation split, limiting the independence of performance estimates. A dash means the model has no output for that finding.

| Finding (benchmark set) | Ensemble | Model A, pediatric EfficientNet-B0 | Model B, CheXpert-trained EfficientNet-B0 | Model C, TorchXRayVision DenseNet-121 |
|---|---|---|---|---|
| Pneumonia (Kermany pediatric test) | 0.95 | 0.97 | 0.84 | 0.65 |
| Normal study (CheXpert validation) | 0.93 | 0.88 | 0.91 | — |
| Edema | 0.92 | — | 0.92 | 0.85 |
| Pleural effusion | 0.90 | — | 0.89 | 0.86 |
| Consolidation | 0.90 | — | 0.87 | 0.88 |
| Lung opacity | 0.89 | — | 0.88 | 0.88 |
| Cardiomegaly | 0.84 | — | 0.81 | 0.80 |
| Atelectasis | 0.84 | — | 0.81 | 0.83 |
| Enlarged cardiomediastinum | 0.82 | — | 0.55 | 0.82 |
| Pneumonia (CheXpert validation, 8 positives) | 0.77 | 0.74 | 0.72 | 0.75 |
| Pneumothorax (CheXpert validation, 7 positives) | 0.75 | — | 0.78 | 0.60 |

On the CheXpert validation split, ensemble AUROC for the eight findings with at least 10 positive cases ranged from 0.82 (0.76–0.87) for enlarged cardiomediastinum to 0.93 (0.88–0.96) for a normal study. Confidence intervals were wide for pneumonia (0.77, 0.61–0.91; 8 positive cases) and pneumothorax (0.75, 0.54–0.93; 7 positive cases). Lung lesion and pleural thickening had one positive case each and fracture none, so their AUROCs are not reported. On this split, the ensemble AUROC was never more than 0.002 below that of its best single member for any finding with at least 10 positive cases (edema 0.921 versus 0.922; enlarged cardiomediastinum 0.819 versus 0.821); on the Kermany set, by contrast, the ensemble (0.95) was below the pediatric model alone (0.97). The CheXpert-trained model reached 0.55 for enlarged cardiomediastinum, against 0.82 for TorchXRayVision (Table 3).

### Default thresholds and potential age-related domain shift

At the default threshold of 0.5, v1 ensemble sensitivity was 2% for pediatric pneumonia, 4% for enlarged cardiomediastinum, 38% for cardiomegaly and 54% for a normal study, at specificities of 93–100%. At thresholds derived on the same data, the corresponding apparent sensitivities were 96%, 67%, 73% and 88% (Table 2). Calibration error was not measured in Stage A.

Differences in performance were consistent with potential population-related domain shift. On pediatric radiographs, the predominantly adult-trained TorchXRayVision model reached an AUROC of 0.65 for pneumonia, against 0.97 for the pediatric model. On the adult CheXpert cohort, the pediatric model reached 0.74 for pneumonia, based on 8 positive cases (Table 3).

### Offline runtime

In Stage A, classification of the 624 Kermany radiographs took 33.1 s and of the 202 CheXpert radiographs 10.3 s, about 51–53 ms per radiograph. This was measured on an Apple M2 laptop with 8 GB RAM, with TorchXRayVision on the integrated GPU through Metal Performance Shaders and both ONNX models on the CPU. These timings exclude saliency maps, segmentation and similar-case retrieval. In a single interactive measurement on the same laptop, after the models had been loaded, classification took 1.01 s and the saliency map 0.58 s; this first call may include one-time initialization. Segmentation accuracy and CPU-only timings will be measured in Stage B.

## Discussion

In Stage A, ŞYPA v1 achieved ensemble AUROCs of 0.82–0.95 for findings with at least 10 positive cases. For pediatric pneumonia, the ensemble achieved 0.95, whereas the dedicated pediatric classifier achieved 0.97 and the predominantly adult-trained TorchXRayVision model achieved 0.65. These differences are consistent with potential population-related domain shift, although the study design does not isolate age from differences in training data, acquisition protocols, reference standards, and model architecture. At the default threshold of 0.5, the ensemble detected only 2% of pediatric pneumonia cases. Although sensitivity increased when the threshold was adjusted using the same benchmark dataset, the resulting estimates cannot establish performance in an independent population. Formal probability calibration was not assessed in Stage A. Both benchmark datasets contributed to development-related decisions, limiting the independence of the performance estimates. These findings illustrate the distinction between discrimination, threshold-dependent classification, probability calibration, and clinical utility [10–13, 17]. Stage B will investigate these limitations on independent test data. The reported AUROCs should not be interpreted as evidence that ŞYPA is sufficiently accurate or safe for routine clinical decision-making.

### Comparison with published work

CheXNet and the CheXpert baselines reported radiologist-comparable AUROCs on test data drawn from their own institutions [7, 8]. On the same validation split, Irvin et al. reported AUROCs of 0.81–0.86 for atelectasis, 0.83–0.85 for cardiomegaly, 0.90–0.94 for consolidation, 0.93–0.94 for edema and 0.93–0.94 for pleural effusion across their uncertainty approaches, with DenseNet-121 ensembles trained on the full training set at 320 × 320 pixels and checkpoints selected on that split [8]. ŞYPA v1 reached 0.84, 0.84, 0.90, 0.92 and 0.90 with a 30,000-image subset at 224 × 224 pixels: comparable for atelectasis and cardiomegaly, at the lower end for consolidation, and lower for edema and pleural effusion. Both sets of estimates may be optimistic because the split guided model selection; differences in image- versus study-level evaluation also limit direct comparison. Cross-dataset evaluations of TorchXRayVision models, and a systematic review of external validations in radiology, show that accuracy usually falls outside the development data [9, 13]; our pediatric results are consistent with potential population-related domain shift. For tuberculosis, which ŞYPA does not yet detect, commercial computer-aided detection products have been evaluated against microbiological reference standards in high-burden settings [56], and WHO limits their recommended use to people aged 15 years and older [2]. Any future ŞYPA tuberculosis module will need the same reference standard and age limits.

Operationalizing trustworthy AI in the clinic. Trust in clinical AI depends on the system’s integration into clinical work [18]. Offline execution is designed to avoid connectivity dependence and keep images on the local computer. ŞYPA provides saliency maps for the highest-ranked finding and anatomical visualizations intended to support clinician review. However, these visualizations do not constitute independent diagnostic evidence, and their localization accuracy, fidelity to the ensemble decision, and effects on clinician behavior have not been established [16]. The clinician-first “Lukman vs AI” mode was designed to encourage independent interpretation before AI-generated findings are revealed and to mitigate automation bias [22, 57]. Whether it improves diagnostic accuracy, reduces automation bias, or affects decision-making time remains to be evaluated. The proposed v2 safety layer incorporates recalibration and a three-zone approach with deferral for uncertain cases [18]. These components have been implemented in evaluation scripts but have not yet been integrated into the application or independently validated. Their potential safety benefits remain hypothetical. Subgroup analyses and continuous monitoring are needed because aggregate metrics can hide clinically important failures [58].

Equity and low-resource deployment. ŞYPA was designed to address potential barriers to AI-based chest radiograph decision support, particularly internet connectivity, access to specialized computing infrastructure, and the availability of medical software in locally relevant languages. Offline execution and a multilingual interface may improve technical accessibility, but do not establish affordability, usability, equitable diagnostic performance, or improved access to healthcare. The present evaluation did not include patients, clinicians, healthcare facilities, or imaging devices from Turkmenistan. Pediatric performance needs separate evidence [19], and workforce readiness varies within and between countries [20, 21]. Further research should assess clinically relevant age groups, imaging devices, acquisition protocols, local workforce readiness, implementation costs, data governance, and referral capacity. The accuracy of Turkmen and Russian medical terminology in the interface and reports has not yet been reviewed by clinicians; before Phase 2, two practicing clinicians who are native speakers will review the Turkmen and Russian terms. A deferral mechanism can only contribute to patient safety when an appropriate and accessible pathway exists for additional clinical or radiological assessment.

### Limitations

This study has nine main limitations.

1. No local data were used. Radiographs from the United States and China (the Vietnamese data are planned for Stage B) may differ from those produced by Central Asian radiography and fluorography units [5]; performance on local devices is unknown. The public datasets were chosen for practical reasons, not to represent the intended patients. The test data contained no infants and no patients aged 6 to 17 years; ŞYPA should not be used at these ages until it has been evaluated there. Low-quality scans had been removed from the Kermany dataset, and ŞYPA does not check image quality, so its performance on poor radiographs is unknown.
2. The independence of the benchmark evaluation was limited by several development-related decisions. Model B’s checkpoint was selected using the CheXpert validation split, which was subsequently used for performance evaluation and the derivation of eight decision thresholds. The Kermany test set was used to derive the pediatric pneumonia threshold, rendering threshold-dependent performance estimates obtained on this dataset apparent rather than independently validated. Model A’s checkpoint was selected using only 16 radiographs, potentially resulting in unstable checkpoint selection. The Kermany test set was used repeatedly during development, including after each of three training runs of model A, so results on it may be optimistic. Patient-level separation between the published Kermany splits could not be confirmed, because the dataset has no patient list; no identical image or file-name identifier was found in both. TorchXRayVision was pretrained on multiple chest radiograph datasets, including CheXpert, and exact image-level and patient-level independence from the present benchmark images has not been established. The teaching cases and similar-case library were drawn from the benchmark datasets and were not independently evaluated. These limitations restrict interpretation and underline the need for independent evaluation of a fully specified and locked system.
3. The design is retrospective. Reference standards differ between datasets: report-derived labels for CheXpert training, physician grading for the Kermany data and radiologist consensus for the CheXpert validation set and the planned adult VinDr test set. Label noise in public datasets may bias estimates in either direction.
4. Several findings had fewer than 10 positive cases, giving wide confidence intervals, and ŞYPA has no tuberculosis output.
5. The saliency maps have not been validated for explanatory fidelity to the ensemble or against radiologist-marked regions [16], and the age-specific CTR limits come from manual measurements in historical cohorts [40, 41] and have not been validated for ŞYPA’s mask-based CTR.
6. Stage A runtimes were measured on one laptop with partial GPU acceleration; CPU-only performance is still to be measured.
7. No reader study and no outcome study have been performed, so the effect of ŞYPA on clinical decisions is unknown.
8. ŞYPA is not registered as a medical device, and the requirements for software as a medical device in Turkmenistan have not yet been clarified with the Ministry of Health and Medical Industry; applicable regulatory requirements must be clarified and satisfied before clinical use. Responsibility for every diagnosis remains with the clinician.
9. No external validation has been performed yet; the planned Stage B analysis will investigate whether the benchmark results hold on independent data. Its label mapping (S1 Table) is imperfect: enlarged cardiomediastinum has no VinDr counterpart, some VinDr labels are broader or narrower than the corresponding ŞYPA findings, and the recalibration samples come from the same hospitals as the test sets, so v2 estimates will reflect local recalibration rather than out-of-the-box performance.

### Future research directions

The next step is Stage B: the external validation of v1 and v2 on VinDr-CXR and VinDr-PCXR, with the analysis plan registered on the Open Science Framework before the data are accessed. Segmentation accuracy on the JSRT radiographs with SCR masks and CPU-only runtime will be measured at the same time.

Phase 2 will collect de-identified radiographs and fluorograms retrospectively from partner clinics in Turkmenistan, after ethics approval. Each image will be labeled independently by at least two radiologists, with a third adjudicating disagreements, because agreement between readers can be limited [6]. To estimate a sensitivity of 0.90 with a 95% confidence interval of ±0.05, 139 abnormal radiographs are needed; to estimate a specificity of 0.80 with the same precision, 246 normal radiographs are needed [59]. The total sample therefore depends on local prevalence.

ŞYPA will then run in a silent mode, in which its outputs are stored but not shown, and its findings will be compared with final clinical diagnoses. Clinical data will be added to the image result: the WHO respiratory-rate criteria for pneumonia in children [60] and the CURB-65 severity score in adults [61]. A reader study following DECIDE-AI [62] will compare clinicians with and without ŞYPA for accuracy, agreement (Cohen’s κ) and time to decision. Acceptance and usability will be measured with an established technology-acceptance model such as UTAUT2 [63], building on experience from digital health applications [64]. Performance will be re-validated periodically to detect drift, and a tuberculosis module will be developed only with a microbiological reference standard [2, 56]. When the models are retrained, development data will be split at the patient level, images will be padded to a square instead of stretched, horizontal flipping will be excluded, and an adult pneumonia model will be fine-tuned on the RSNA data [33].

## Conclusions

ŞYPA demonstrates the technical feasibility of offline chest radiograph classification on a consumer laptop within a multilingual research prototype designed to support clinician review. The retrospective benchmark evaluation identified promising discriminatory performance but also substantial limitations, including threshold-related classification failures, potential age-related domain shift, and limited independence of the evaluation datasets. High AUROC values alone are insufficient to establish the clinical reliability of AI-based decision support. Independent external validation, probability recalibration, evaluation of clinically appropriate decision thresholds and deferral mechanisms, prospective assessment on local radiographs and fluorograms against appropriate reference standards, and regulatory review are required before routine clinical use can be considered. Future research will investigate these requirements through external adult and pediatric datasets, local clinical validation, and human–AI interaction studies. Until appropriate clinical evidence and regulatory requirements have been addressed, ŞYPA should remain a research and teaching prototype rather than a tool for routine patient management.

## Data Availability

The minimal data set underlying the findings of this study, together with all code required to reproduce the analyses, is available at Zenodo under a CC BY 4.0 licence via [https://doi.org/10.5281/zenodo.25040691]. The archive contains the source code of ŞYPA, the training and evaluation scripts, the build code for the similar-case library and the teaching cases, the image identifiers of all 826 reference radiographs, per-image model outputs linked to these identifiers, and the weights of Model A and of the ensemble components where licensing permits. The study used the following existing third-party data sources: (1) the pediatric chest radiograph dataset by Kermany et al., available under CC BY 4.0 from Mendeley Data (https://doi.org/10.17632/rscbjbr9sj.2) and (2) the CheXpert dataset, available to researchers from the Stanford Center for Artificial Intelligence in Medicine and Imaging (https://aimi.stanford.edu/shared-datasets) after registration and acceptance of the CheXpert Research Use Agreement. The TorchXRayVision DenseNet-121 model is publicly available at https://github.com/mlmed/torchxrayvision.

https://doi.org/10.17632/rscbjbr9sj.2

https://github.com/mlmed/torchxrayvision

https://aimi.stanford.edu/shared-datasets

https://doi.org/10.5281/zenodo.25597096

## Declarations

### Data Availability

This study analyzed previously published, de-identified chest radiograph datasets. The pediatric chest radiographs were obtained from the Kaggle distribution of the Kermany dataset (https://www.kaggle.com/datasets/paultimothymooney/chest-xray-pneumonia), derived from the collection available through Mendeley Data (https://doi.org/10.17632/rscbjbr9sj.2). CheXpert is available from Stanford University (https://stanfordmlgroup.github.io/competitions/chexpert/) under its research use agreement. Researchers may obtain access to the datasets directly from their respective providers under the applicable conditions. Third-party images will not be redistributed where prohibited by the applicable data use agreements. The analysis-specific data underlying Stage A, including per-image prediction scores, reference labels where redistribution is permitted, decision thresholds, and associated evaluation metadata, are available in a public research repository (Zenodo, open access under a CC BY 4.0 license; https://doi.org/10.5281/zenodo.25040691). Restrictions on redistribution are documented in the record together with instructions for obtaining access. The source code and evaluation scripts are available as described in Code Availability. The planned Stage B datasets were not analyzed in the present study: VinDr-CXR (https://physionet.org/content/vindr-cxr/1.0.0/), VinDr-PCXR (https://physionet.org/content/vindr-pcxr/1.0.0/; doi: 10.13026/k8qc-na36), JSRT (http://db.jsrt.or.jp/eng.php), and SCR (https://zenodo.org/record/7056076).

### Code Availability

The ŞYPA source code, model training and inference scripts, preprocessing procedures, decision threshold configuration, and evaluation scripts necessary to reproduce the Stage A findings are available at Zenodo under an MIT license (https://doi.org/10.5281/zenodo.25597096). The archived release contains the evaluated software version, commit e67ee39 (5 October 2026), and a later version, commit c1b4135 (28 October 2026), which includes the subsequent additions of DICOM handling (commit 8045378, 5 October 2026) and similar-case retrieval (commit c49dda2, 6 October 2026). Installation instructions, software dependencies, model configuration files, and procedures for reproducing the analyses accompany the archived code. Model weights trained on CheXpert will be distributed only to the extent permitted by its research use agreement; where redistribution is prohibited, the training procedures and reconstruction instructions will be provided to eligible researchers. Pretrained TorchXRayVision (https://github.com/mlmed/torchxrayvision) and RAD-DINO (https://huggingface.co/microsoft/rad-dino) models are available from their original sources under their respective licensing and access conditions. The similar-case library and the teaching cases consist of the 826 benchmark radiographs, including 202 CheXpert images, and will not be redistributed; their image identifiers are in the data record (Data Availability), and the code used to build the similar-case library is in the archive.

### Author Contributions

DS: Conceptualization, Data curation, Investigation, Methodology, Software, Validation, Writing – original draft, Writing – review & editing.

GS: Conceptualization, Data curation, Formal analysis, Investigation, Methodology, Project administration, Software, Validation, Visualization, Writing – original draft, Writing – review & editing.

HCB: Methodology, Supervision, Writing – review & editing.

TS: Conceptualization, Methodology, Project administration, Writing – review & editing.

## Acknowledgments

The authors thank the creators and annotators of the Kermany and CheXpert datasets and the developers of TorchXRayVision and RAD-DINO for making their datasets and models accessible to the research community.

## Use of Generative Artificial Intelligence

Generative artificial intelligence tools were used to support manuscript preparation and development of the ŞYPA software. Claude (Anthropic, accessed through claude.ai, including the models Claude Opus 4.6, Claude Opus 5.5, and Claude Opus 5.6) assisted with drafting and editing the English-language text, organizing reporting against TRIPOD+AI and CLAIM, checking bibliographic metadata, and developing application code and evaluation scripts. ChatGPT (OpenAI) was additionally used to assist with editorial restructuring, preparation of the abstract and author summary, alignment with journal submission requirements, and identification of methodological reporting issues. All numerical results were obtained from the authors’ evaluation scripts and associated logs. The authors are responsible for independently verifying AI-assisted code, methodological descriptions, bibliographic information, and manuscript content against the original research materials and relevant sources. The authors take full responsibility for the scientific accuracy, integrity, and final content of the manuscript.

## Patient and Public Involvement

Patients and members of the public were not involved in the design, conduct, or reporting of this retrospective benchmark evaluation. Before Phase 2, clinicians from partner clinics will review the interface, the reports and the defer-to-radiologist workflow.

## Protocol and Registration

No protocol was written or registered for Stage A; the analysis rules existed only in the code of the evaluation script. The proposed Stage B analysis plan, including dataset selection, outcome definitions, label mapping (S1 Table), recalibration procedures, decision thresholds, and statistical tests, will be registered on the Open Science Framework before external test data are accessed or analyzed. Stage B analyses have not been conducted and are not among the findings reported here.

## Supporting Information

S1 Table describes the proposed label mapping for Stage B, and S2 Table describes the planned external test datasets and recalibration samples. The tables are included after the references.

**S1 Table.**
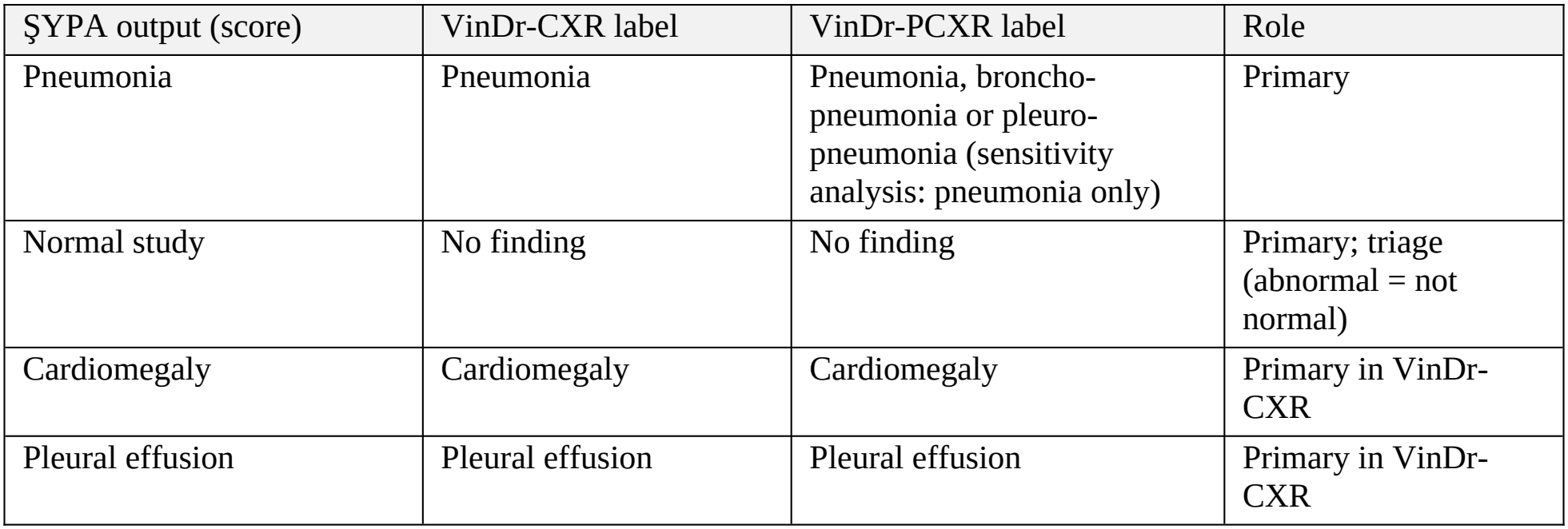
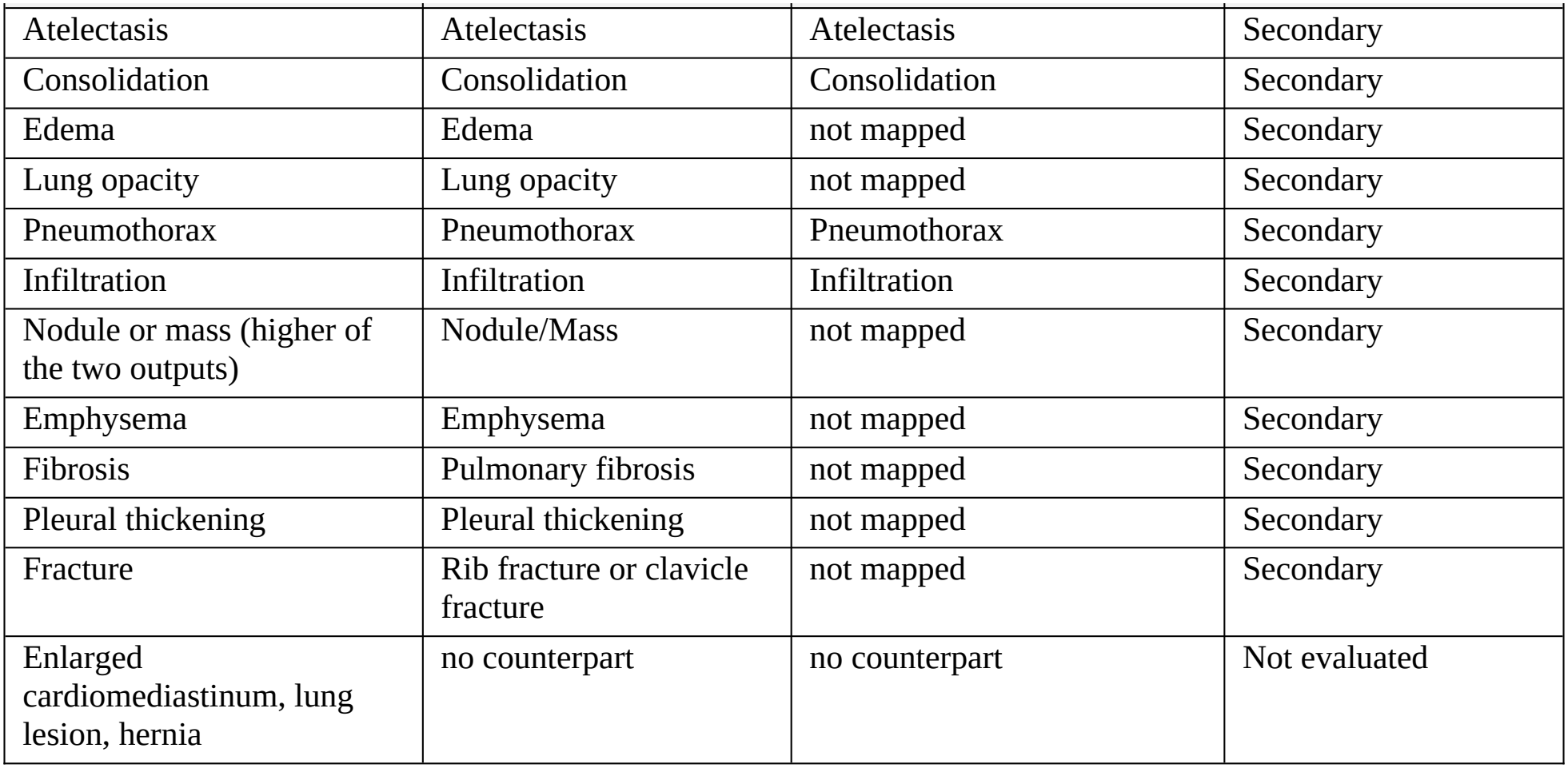
Proposed mapping between ŞYPA outputs and VinDr labels. Reference labels are read from the image-level label files of each dataset (image_labels_train.csv and image_labels_test.csv), which record local findings, marked with bounding boxes in the annotation files, as well as global diagnoses, which have no boxes; the boxes themselves are not used. In VinDr-CXR, Pneumonia and No finding are global labels and all other mapped labels are local findings; in VinDr-PCXR, Pneumonia, Pleuro-pneumonia and No finding are diagnoses. VinDr-CXR labels are binary, without an uncertain category, and in both datasets a missing entry counts as absent. Where a file contains one row per reader, a label is positive when at least half of the readers marked it: at least two of the three independent readers in the VinDr-CXR training split, and the single reader in the VinDr-PCXR training split, in which each radiograph was annotated by one radiologist. Test labels are the published reference standard; in VinDr-CXR this is one consensus row per radiograph. Where several ŞYPA outputs are listed, the score is the highest of them; where several labels are listed, a radiograph is positive when any of them is positive. Column names are matched without regard to case, spaces and punctuation, alternative spellings are listed in the mapping file, the evaluation script records the matched columns, and a label that cannot be matched is not evaluated.

**S2 Table.** External test sets and recalibration samples.

| Characteristic | VinDr-CXR | VinDr-PCXR |
|---|---|---|
| Source | Two hospitals in Hanoi, Vietnam [30] | A pediatric hospital in Vietnam, 2020–2021 [31] |
| Population | Adults | Children younger than 10 years |
| Projection and format | Posteroanterior; DICOM | Posteroanterior; DICOM |
| Test split | 3,000 radiographs (2,052 normal, 948 abnormal) | 1,397 radiographs |
| Test reference standard | Three independent readings resolved by two senior radiologists (consensus of five) | Radiologist annotation; no consensus or second reading is described for the test split |
| Label set | 22 local findings, 6 global diagnoses | 36 local findings, 15 diagnoses |
| Recalibration sample | 2,000 radiographs drawn at random (seed 2026) from the 15,000-image training split; three independent readers per radiograph, label positive when at least two mark it | 2,000 radiographs drawn at random (seed 2026) from the 7,728-image training split; one radiologist per radiograph |

